# Gut-derived *Enterobacteriaceae* within hepatic B cells associate with B cell activation and immunoglobulin production in autoimmune hepatitis: evidence for a putative Trojan horse mechanism

**DOI:** 10.64898/2026.12.28.26371452

**Authors:** Chunyang Huang, Yanan Qu, Yanmin Liu, Yang Zhang, Shijie Zhang, Haitao Zhang, Yuan Liu, Yuanyue Guan, Wen Gao, Zhen Li, Bin Sun, Binghui Li, Yuxue Gao, Yingmei Feng, Xinxin Wang, Lijian Kang, Shan Guo, Shan Lu, Fang Xie, Qingqi Chang, Yanjun Wang

## Abstract

**Aims and Methods:** Autoimmune hepatitis (AIH) is a chronic immune-mediated liver disease with unknown triggers. Here, we integrated proteomic and spatial imaging analyses of liver tissues from AIH patients and healthy donors to investigate gut-derived *Enterobacteriaceae* (GDE) in intrahepatic B-cell pathology.

**Results:** Proteomics revealed coordinated upregulation of MHC class II molecules (CD74, HLA-DRA/DRB1/DRB5) and immunoglobulins (IGHG1, IGHM, IGHA1) in AIH livers, which correlated with the B-cell activation/differentiation markers MZB1 and CD38, implicating MZB1^+^CD38^+^ plasmablasts, rather than mature plasma cells, as the likely source of local immunoglobulin production. This intrahepatic B-cell activation correlated with the severity of liver injury and with serum IgG levels. Among the 184 detected GDE proteins, 20 were significantly elevated in AIH livers and correlated with hepatic MHC-II molecules, immunoglobulins, B-cell markers, and clinical features including female sex, hepatic injury, and hypergammaglobulinemia.

Spatial imaging visualized GDE within portal veins, captured and translocated into the liver parenchyma predominantly by CD19^+^CD68^+^ phagocytic B cells, with subsequent detection of GDE within hepatocytes at the interface. Hepatic GDE burden was quantitatively linked to B-cell activation and antigen-presenting phenotype. GDE^+^ phagocytic B cells constituted the vast majority of HLA-DRA^+^ cells in AIH (96.74%) and were correlated with liver injury. GDE^+^ CD19^+^ B cells were attenuated by immunosuppressive therapy.

**Conclusions:** These findings suggest a gut–liver axis mechanism in which B cells may act as “Trojan horses” shuttling enterobacteria into the liver and promoting B-cell activation and local immunoglobulin synthesis. Gut-derived *Enterobacteriaceae* and CD19^+^CD68^+^ phagocytic B cells represent potential diagnostic and therapeutic entry points for AIH, pending functional validation.

## 1. Introduction

Autoimmune hepatitis (AIH) is a chronic progressive immune-mediated inflammatory liver disease characterized by circulating autoantibodies, hypergammaglobulinemia, and interface hepatitis [1,2]. Despite increasing global incidence, particularly among elderly women, its pathogenesis remains incompletely defined [3‒5]. While dysregulated CD4^+^ T-cell responses have been a central focus [6‒9], accumulating evidence positions B lymphocytes as pivotal orchestrators of AIH immunopathology, with roles extending beyond autoantibody production to antigen presentation, cytokine secretion, and T-cell regulation [10‒13].

Clinical hallmarks reflect B-cell hyperactivity, including characteristic autoantibodies, plasma cell-rich portal infiltrates, and elevated BAFF levels [1,2,14]. Dynamic shifts in B cell subsets, such as expansion of antibody-secreting cells (ASCs) and formation of intrahepatic ectopic germinal centers, underscore their pathogenic role [15,16]. The therapeutic efficacy of B-cell-depleting agents (e.g., rituximab) in refractory AIH provides direct clinical evidence for their contribution [13,17].

Functionally, B cells bridge innate and adaptive immunity. As efficient antigen-presenting cells (APCs), they constitutively express MHC class II molecules to activate CD4^+^ T cells [18,19]. Upon B-cell receptor (BCR) engagement, they differentiate into ASCs, driving localized antibody production [20,21]. This dual capacity positions B cells as potential central integrators of pathogenic signals.

The gut-liver axis represents a key source of microbial signals, enabling translocation of microbial products and bacteria via the portal vein [22,23]. While hepatic immune tolerance normally prevails [24], gut dysbiosis or increased intestinal permeability can trigger pathological translocation and inflammation ‒ a mechanism implicated in various chronic liver diseases [25,26]. Alterations in gut microbiota, including expansions of *Enterobacteriaceae*, have been associated with AIH [27‒29]. Although microbial antigens can directly promote B-cell activation and germinal center responses [27], the precise cellular and molecular mechanisms linking gut-derived pathogens to intrahepatic B-cell pathology remain elusive.

Based on this framework, we hypothesized that B cells act as critical conduits, physically capturing gut-derived pathogens in the portal circulation and shuttling them into the hepatic parenchyma, thereby constituting a “Trojan horse” mechanism in AIH pathogenesis. This study integrates multimodal analyses (proteomics, high-resolution fluorescence in situ hybridization [FISH], and spatial immunophenotyping) to test this hypothesis and elucidate a novel B-cell-centered gut-liver axis circuit in AIH.

## 2. Patients and Methods

### Summary

A total of 29 unique patients with autoimmune hepatitis (AIH) and 6 healthy donors (HD) were included in this study. Proteomic profiling was performed on formalin-fixed, paraffin-embedded (FFPE) liver tissues from 17 AIH patients (Cohort 1) and 5 HD. Spatial imaging (GDE-FISH and multiplex immunofluorescence) was conducted on an expanded cohort of 12 AIH patients (Cohort 2) and 6 HD. Five HD overlapped between the two cohorts, enabling direct integration of proteomic and spatial data. Correlative analyses connected microbial, immunological, and clinical parameters. Details on the patients and methods are available in the supplementary materials.

## 3. Results

### 3.1 Study Cohort Characteristics

The clinical characteristics of the AIH patients and HD are summarized in Table 1. AIH patients exhibited significantly higher ALT (*P* = 0.0377) and AST (*P* = 0.0044) levels than HD controls, together with the expected female predominance (79.3% female). No significant differences were observed between AIH Cohort 1 and Cohort 2 in sex, age, ALT, AST, total bilirubin, albumin (ALB), IgG, GGT, ALP, or white blood cell (WBC) counts (all *P* > 0.05; Table S1), indicating consistency between the two cohorts.

**Table 1.** Clinical characteristics of healthy donors and AIH patients.

| Clinical parameters | HD(n=6) | AIH(n=29） | *P* value |
|---|---|---|---|
| Female, n (%) | 1(16.7%) | 23(79.3%) | 0.0071** |
| Age(years) | 54.0(46.5,63.8) | 54.0 (41.0, 66.0) | 0.844 |
| ALT (U/L) | 28.5 (18.8, 48.0) | 56.5 (39.8, 157.8) | 0.0377* |
| AST (U/L) | 24.5 (23.3, 38.5) | 89.0 (58.0, 223.5) | 0.0044** |
| WBC(×10<sup>9</sup>/L) | 8.99 (5.80, 12.13) | 5.20 (4.48, 6.43) | 0.0541 |

Notes: Between-group differences in sex were assessed using Fisher’s exact test, and continuous variables were compared using the Mann–Whitney U test. All statistical analyses were two-sided, and *P* < 0.05 was considered statistically significant. AIH, autoimmune hepatitis; HD, healthy donors.

### 3.2 Coordinated Upregulation of MHC Class II Molecules and Immunoglobulins in AIH Livers

Proteomic analysis of liver tissues from Cohort 1 revealed significant enrichment of the KEGG pathways “Antigen processing and presentation” and “Immune network for IgA production” in AIH livers (Fig. 1.A). Twelve MHC class II-related and six MHC class I-related proteins were detected; among them, the MHC-II components CD74 (HG2A) (Fold Change(FC) = 4.85, *q* < 0.0001), HLA-DRA (FC = 4.20, *q* < 0.0001), HLA-DRB1 (FC = 3.97, *q* < 0.0001), and HLA-DRB5 (FC = 3.89, *q* < 0.0001) (Fig. 1.B), together with the MHC-I molecule HLA-A (FC = 3.17, *q* < 0.0001) (Fig. 1.C), showed the most pronounced increases.

**Fig. 1.**
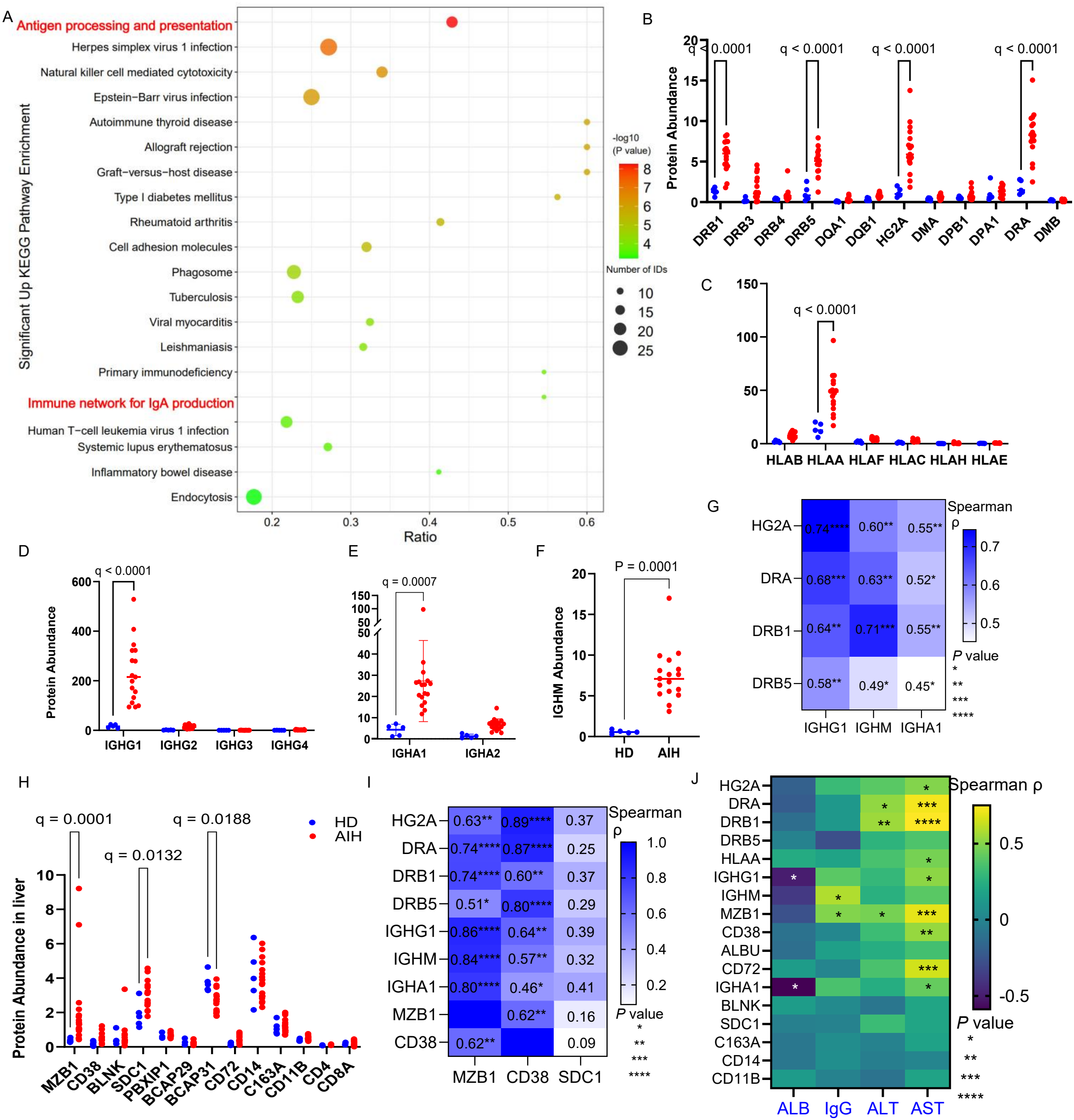
Coordinated upregulation of MHC class II molecules and immunoglobulins in AIH livers. (A) KEGG pathway enrichment analysis. (B) Hepatic expression of the MHC class II molecules CD74, HLA-DRA, HLA-DRB1, and HLA-DRB5 in AIH vs. HD. (C) Hepatic expression of MHC class I molecules; only HLA-A was upregulated. (D‒F) Hepatic levels of IGHG1, IGHM, and IGHA1. (G) Correlation matrix showing strong positive correlations between immunoglobulins and MHC-II molecules. (H) Hepatic expression of B cell-related proteins and professional APC and T cell markers in AIH vs. HD. (I) Correlation matrix between immunoglobulins, MHC-II molecules, and the hepatic abundance of MZB1, CD38, BLNK, and SDC1. (J) Correlation matrix between hepatic protein abundance (black) and matched clinical parameters (blue). FC, fold change, P or q value as indicated.

Concurrently, among all detected immunoglobulin (Ig) heavy chains, IGHG1 (FC = 7.98, *q* < 0.0001), IGHM (FC = 7.94, *q* = 0.0002), and IGHA1 (FC = 3.12, *q* = 0.0031) were significantly elevated in AIH livers (Fig. 1.D‒F). These Igs correlated strongly and positively with the upregulated MHC class II molecules: IGHG1 with CD74 (Spearman ρ = 0.74, *P* < 0.0001), HLA-DRA (ρ = 0.68, *P* = 0.0005), HLA-DRB1 (ρ = 0.64, *P* = 0.0013), and HLA-DRB5 (ρ = 0.58, *P* = 0.0051); IGHM with CD74 (ρ = 0.60, *P* = 0.0034), HLA-DRA (ρ = 0.63, *P* = 0.0016), HLA-DRB1 (ρ = 0.71, *P* = 0.0003), and HLA-DRB5 (ρ = 0.49, *P* = 0.0198); and IGHA1 with CD74 (ρ = 0.55, *P* = 0.0078), HLA-DRA (ρ = 0.52, *P* = 0.0124), and HLA-DRB5 (ρ = 0.45, *P* = 0.0346) (Fig. 1.G).

Similarly, among all detected Ig light chains, IGLC2 (FC = 6.72, *q* < 0.0001), IGKC (FC = 6.49, *q* < 0.0001), and KV315 (FC = 7.54, *q* = 0.0027) were significantly increased in AIH livers (Fig. S1.A). These light chains also correlated strongly with the upregulated MHC-II molecules: IGLC2 with CD74 (ρ = 0.73, *P* = 0.0001), HLA-DRA (ρ = 0.59, *P* = 0.0035), HLA-DRB1 (ρ = 0.61, *P* = 0.0027), HLA-DRB5 (ρ = 0.55, *P* = 0.0027), and HLA-A (ρ = 0.61, *P* = 0.0027); IGKC with CD74 (ρ = 0.77, *P* < 0.0001), HLA-DRA (ρ = 0.67, *P* = 0.0007), HLA-DRB1 (ρ = 0.56, *P* = 0.0068), HLA-DRB5 (ρ = 0.65, *P* = 0.0012), and HLA-A (ρ = 0.65, *P* = 0.0011); and KV315 with CD74 (ρ = 0.75, *P* < 0.0001), HLA-DRA (ρ = 0.72, *P* = 0.0002), HLA-DRB1 (ρ = 0.65, *P* = 0.0011), HLA-DRB5 (ρ = 0.71, *P* = 0.0002), and HLA-A (ρ = 0.80, *P* < 0.0001) (Fig. S1.B). Likewise, the three upregulated light chains correlated significantly with the upregulated heavy chains IGHG1, IGHM, and IGHA1 (all ρ > 0.70, *P* < 0.0002) (Fig. S1.B). Collectively, these findings indicate a coordinated local upregulation of MHC class II molecules and immunoglobulins in AIH livers.

### 3.3 MZB1^+^CD38^+^ Plasmablasts, Rather Than Plasma Cells, Likely Underlie the Hepatic MHC-II and Immunoglobulin Upregulation

To identify the cellular source of these upregulated signals, we examined proteomic markers of professional antigen-presenting cells (APCs) (monocytes/macrophages, dendritic cells, and B cells) and T cells. Monocyte/macrophage markers (CD14, CD163[C163A]), the conventional DC marker CD11B, and T cell markers (CD4, CD8A) showed no significant differences between AIH and HD livers (Fig. 1.H).

In contrast, eight B cell-related proteins were detected including MZB1, BCAP29, BCAP31, SDC1, CD38, BLNK, PBXIP1, and CD72, among which MZB1 (marginal zone B and B1 cell-specific protein; FC = 4.93, *q* = 0.0004) and SDC1 (CD138, a hallmark of mature plasma cells; FC = 1.56, *q* = 0.0132) were significantly elevated in AIH livers (Fig. 1.H). MZB1 correlated strongly with Igs (IGHG1: ρ = 0.86, *P* < 0.0001; IGHM: ρ = 0.84, *P* < 0.0001; IGHA1: ρ = 0.80, *P* < 0.0001 [Fig. 1.I]; IGLC2: ρ = 0.77, *P* < 0.0001; IGKC: ρ = 0.81, *P* < 0.0001; KV315: ρ = 0.79, *P* < 0.0001 [Fig. S1.B]) and with the B cell activation/differentiation marker CD38 (ρ = 0.62, *P* = 0.0021) (Fig. 1.I), indicating that MZB1 upregulation links B cell activation to both IgM production and class switching to IGHG1/IGHA1 in AIH livers.

Similarly, CD38 (a hallmark of B cell activation and plasma cell differentiation) correlated with Igs (IGHM: ρ = 0.51, *P* = 0.0056; IGHG1: ρ = 0.64, *P* = 0.0013; IGHA1: ρ = 0.46, *P* = 0.0326) and with MZB1 (ρ = 0.62, *P* = 0.0021) (Fig. 1.I). Moreover, CD38 correlated with the upregulated light chains (IGLC2: ρ = 0.54, *P* = 0.0089; IGKC: ρ = 0.69, *P* = 0.0004; KV315: ρ = 0.80, *P* < 0.0001) (Fig. S1.B), further supporting a close association between B cell activation and local Ig production in the AIH liver.

Collectively, MZB1 and CD38 formed a distinct correlated cluster, likely reflecting an activated, differentiating B cell phenotype in AIH livers. These MZB1^+^CD38^+^ cells were strongly associated with IGHM upregulation and class switching to IGHG1/IGHA1, which are hallmarks of plasmablasts; we therefore refer to this population as plasmablasts. By contrast, SDC1 showed no significant correlation with IGHG1, IGHA1, IGHM, IGKC, or KV315, and correlated only with IGLC2 (ρ = 0.54, *P* = 0.0091) (Fig. 1.I; Fig. S1.B). Together, these findings suggest that plasmablasts, rather than terminally differentiated plasma cells, may be the major source of the increased Igs in AIH livers.

Furthermore, MZB1 and CD38 correlated tightly with MHC class II molecules: MZB1 with CD74 (ρ = 0.63, *P* = 0.0018), HLA-DRA (ρ = 0.74, *P* < 0.0001), HLA-DRB1 (ρ = 0.74, *P* < 0.0001), and HLA-DRB5 (ρ = 0.51, *P* = 0.0151); and CD38 with CD74 (ρ = 0.89, *P* < 0.0001), HLA-DRA (ρ = 0.87, *P* < 0.0001), HLA-DRB1 (ρ = 0.60, *P* = 0.0031), and HLA-DRB5 (ρ = 0.80, *P* < 0.0001) (Fig. 1.I). These data suggest that activated, differentiating B cells, specifically MZB1^+^CD38^+^ plasmablasts, may be the principal drivers of both MHC-II expression and local Ig production in AIH.

Taken together, our findings support the hypothesis that B cell-derived plasmablasts may play a central role in MHC II-mediated antigen presentation and local Ig synthesis in AIH livers.

### 3.4 Intrahepatic B Cell Activation Correlates with Liver Injury and Serum IgG in AIH

Next, we investigated the association between the intrahepatic B cell activation and hepatic injury in AIH. To this end, we retrospectively analyzed liver function tests obtained at the time of liver biopsy (Table 1) and correlated them with the proteomic data. Serum ALT and AST levels correlated positively with the hepatic abundance of MHC class II components: CD74 (AST: ρ = 0.50, *P* = 0.0176), HLA-DRA (ALT: ρ = 0.53, *P* = 0.0111; AST: ρ = 0.73, *P* = 0.0001), and HLA-DRB1 (ALT: ρ = 0.55, *P* = 0.0075; AST: ρ = 0.75, *P* < 0.0001) (Fig. 1.J). Positive correlations were also observed with hepatic Ig heavy chains (IGHG1-AST: ρ = 0.52, *P* = 0.0129; IGHA1-AST: ρ = 0.43, *P* = 0.0433) (Fig. 1.J), Ig light chains (IGLC2-AST: ρ = 0.51, *P* = 0.0159; IGKC-AST: ρ = 0.57, *P* = 0.0054; KV315-AST: ρ = 0.69, *P* = 0.0004) (Fig. S1.C), and the plasmablast marker MZB1 (ALT: ρ = 0.47, *P* = 0.0263; AST: ρ = 0.70, *P* = 0.0003) (Fig. 1.J). In contrast, serum albumin (ALB) correlated negatively with hepatic IGHG1 (ρ = –0.49, *P* = 0.0485) and IGHA1 (ρ = –0.59, *P* = 0.0145) (Fig. 1.J), as well as with IGLC2 (ρ = –0.52, *P* = 0.0342) (Fig. S1.C). These findings indicate that hepatic injury in AIH is closely associated with the upregulation of MHC-II–mediated antigen presentation and with local B cell differentiation and Ig production.

Furthermore, serum IgG levels correlated with hepatic IGHM (ρ = 0.59, *P* = 0.0139) (Fig. 1.J), IGLC2 (ρ = 0.52, *P* = 0.0350) and IGKC (ρ = 0.49, *P* = 0.0491) (Fig. S1.C), and with MZB1 (ρ = 0.50, *P* = 0.0430) (Fig. 1.J), whereas no such association was observed for hepatic SDC1 (Fig. 1.J). These data indicate that plasmablasts, rather than plasma cells, are associated with serum IgG levels in AIH, consistent with the latest report that ongoing B cell-to-plasma differentiation, rather than plasma cell longevity, maintains the pathogenic antibody responses in lupus[30].

This raises the possibility that serum IgG may originate, at least in part, from local B cell differentiation and Ig production in the AIH liver.

In contrast, the monocyte/macrophage markers CD14 and CD163 showed no such associations with these clinical parameters (Fig. 1.J), further arguing against a major role for monocytes/macrophages in driving the immunoglobulin– and antigen presentation–related changes observed in AIH.

Taken together, these results directly link the intrahepatic B cell/plasmablasts response to both the severity of liver injury and to the systemic hypergammaglobulinemia characteristic of AIH. However, an apparent paradox emerges: given the short-lived, transitional nature of plasmablasts, what sustains persistent immunoglobulin production in AIH liver? This raises the critical question of which local signals continuously recruit B cells and drive their activation and differentiation into Ig-producing cells to maintain this humoral response.

### 3.5 Gut-Derived *Enterobacteriaceae* Proteins Are Linked to B Cell Pathology and Disease Features in AIH

We next explored the potential immunogens driving B cell differentiation in AIH livers. From the same proteomic dataset, a total of 184 gut-derived *Enterobacteriaceae* (GDE) proteins (GDEPs) were identified, whose profiles distinctly clustered AIH and HD samples (Fig. 2.A). Among these, 20 GDEPs were significantly more abundant in AIH livers (FC > 2.0, *q* < 0.05) (Fig. 2.B). These 20 GDEPs correlated strongly with the upregulated MHC class II molecules:19 with HLA-DRB5, 18 with CD74 and HLA-DRA, and 15 with HLA-DRB1 and HLA-A (all ρ > 0.5, *P* < 0.05) (Fig. 2.C), and with the upregulated hepatic Igs and B cell markers: 15 with IGHG1, 16 with IGHM, 15 with IGHA1 (Fig. 2.D), 16 with the Ig light chains IGLC2, IGKC, and KV315 (Fig. 2.E), and 12 and 8 with MZB1 and SDC1, respectively (all ρ > 0.37, *P* < 0.05) (Fig. 2.D). These findings suggest that gut-derived enterobacterial proteins translocate to the AIH liver and associate with the local pathogenic immune response.

**Fig. 2.**
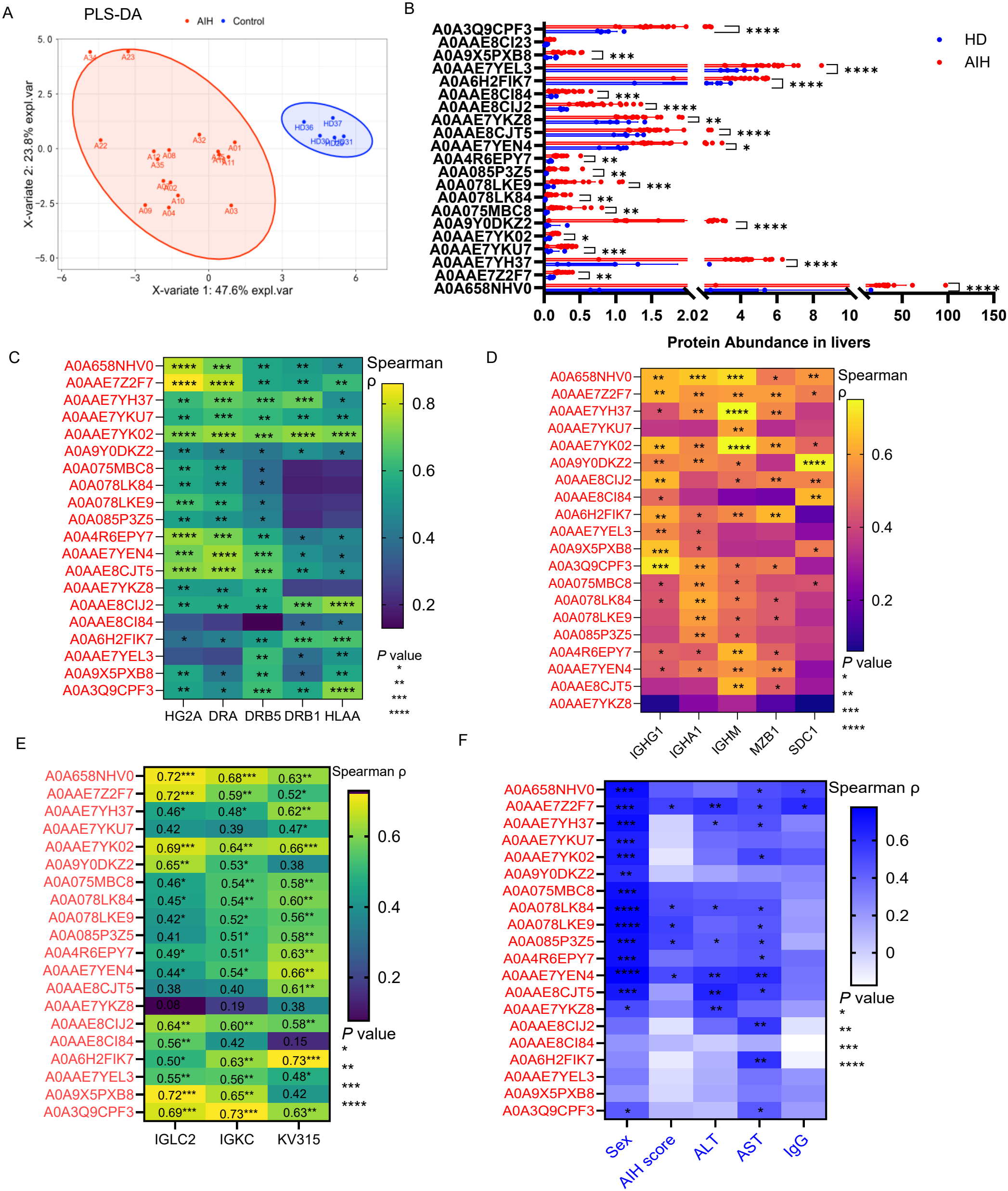
Enterobacteriaceae-derived proteins are linked to B cell pathology and disease features. (A) Hierarchical clustering of the 184 detected GDEPs. (B) Hepatic expression of the 20 upregulated GDEPs in AIH vs. HD (FC > 2.0, *q* < 0.05). (C) GDEPs (red) correlated with each MHC class II molecule (all ρ > 0.5, *P* < 0.05). (D) GDEPs (red) correlated with each immunoglobulin heavy chain or B cell marker (all ρ > 0.37, *P* < 0.05). (E) GDEPs (red) correlated with the Ig light chains IGLC2, IGKC, and KV315. (F) Correlation matrix between GDEPs (red) and matched clinical parameters (blue). Data are shown as mean ±SD. All ρ and P values as indicated.

We further examined the associations between GDEPs and clinical parameters, including sex, AIH score, ALT, AST, and serum IgG. Among the 20 GDEPs, 15 correlated significantly with female sex (all ρ > 0.44, *P* < 0.05), 7 with ALT (all ρ > 0.44, *P* < 0.05), 13 with AST (all ρ > 0.44, *P* < 0.05), 5 with AIH scores (all ρ > 0.50, *P* < 0.05), and 2 with serum IgG (all ρ > 0.52, *P* < 0.05) (Fig. 2.F). Thus, GDEP translocation into the liver is closely associated with female susceptibility, hepatic injury, and hypergammaglobulinemia in AIH.

In summary, these data suggest that translocation of GDEPs into the liver is associated with enhanced antigen presentation, local B cell differentiation, and in situ Ig production in AIH livers, as well as with key clinical characteristics: female susceptibility, hepatic injury, and hypergammaglobulinemia. These findings support a model in which B cells, acting as APCs, capture GDE or GDEPs, become activated, upregulate MHC class II-mediated antigen presentation, and subsequently differentiate into Ig-secreting plasmablasts within the AIH liver.

### 3.6 B Cells Capture and Translocate GDE from Portal Veins into the Liver Parenchyma

To explore whether enterobacteria themselves, rather than only their products, reach the liver in AIH, we designed a GDE-specific probe for fluorescence in situ hybridization (GDE-FISH) and combined it with multiplex immunofluorescence (mIF) on consecutive human liver sections, using a universal 16S rRNA probe as a positive control. GDE-FISH confirmed the presence of GDE in both AIH (Cohort 2, n = 12) and HD livers (n = 6), with a significantly higher GDE load in AIH across multiple parameters: percentage of GDE^+^ area (6.36%±7.79% vs. 0.30% ± 0.16%, *P* = 0.0020), proportion of GDE^+^ cells among nucleated cells (36.13% ±25.14% vs. 2.60% ±1.13%, *P* = 0.0007), density of GDE^+^ cells (2068.89 ±1744.07/mm² vs. 108.46 ± 52.37/mm², *P* = 0.0020), and mean fluorescence intensity (MFI) of the GDE signal (25.51 ±8.71 vs. 18.25 ±1.05, P = 0.1506) (Fig. 3.A‒E).

**Fig. 3.**
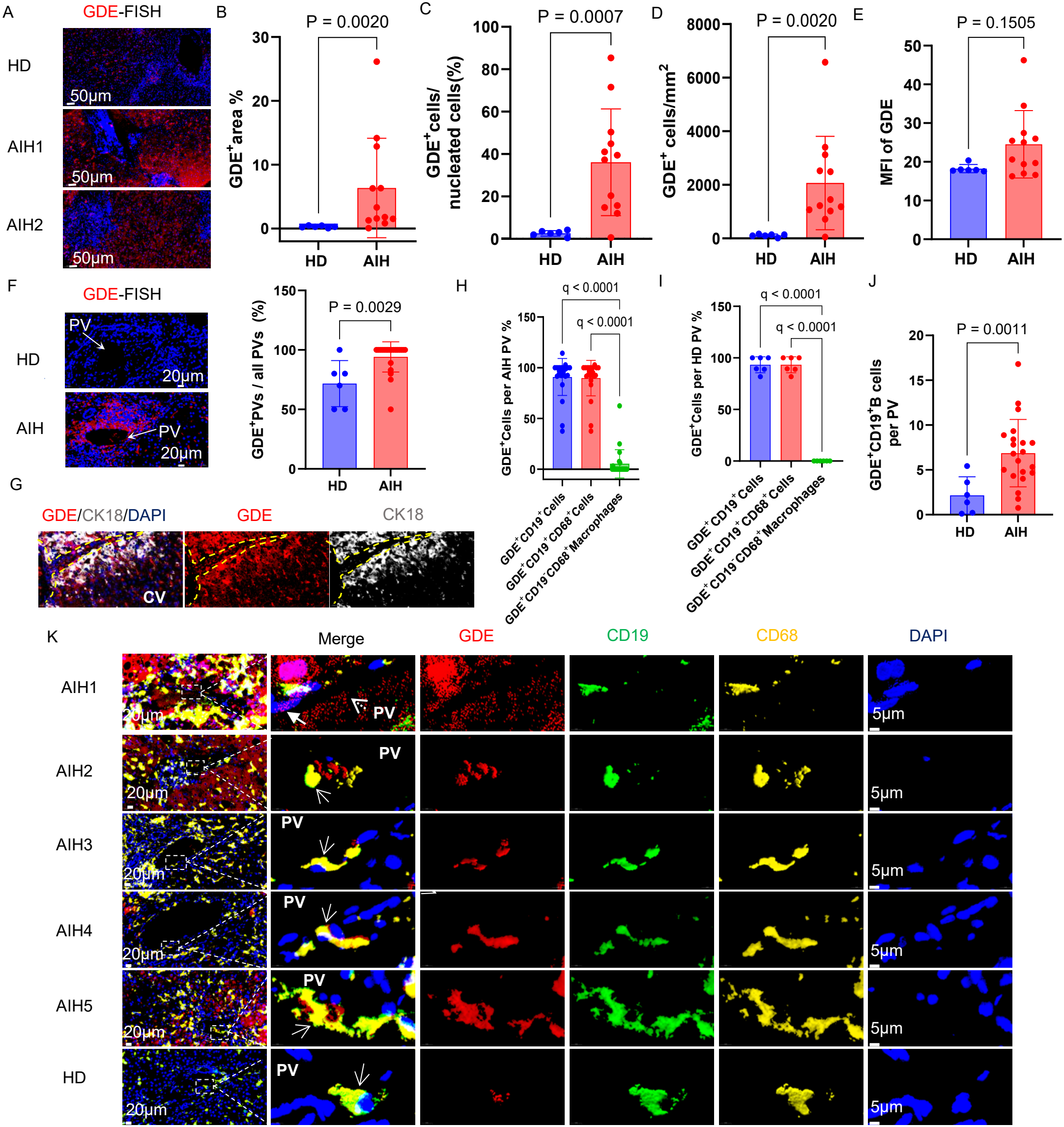
B cells capture and translocate GDE from portal veins into the liver parenchyma. (A) Representative GDE-FISH images of liver samples from AIH (n = 12) and HD (n = 6). (B‒E) Quantification of GDE burden in AIH vs. HD livers: (B) percentage of GDE^+^ area, (C) percentage of GDE^+^ cells, (D) GDE^+^ cell density, and (E) MFI. (F) GDE detection rate in portal veins (PVs). (G) Spatial distribution of GDE in periportal zones and central lobules; the yellow dotted line indicates the interface. (H, I) Cellular identity of GDE^+^ cells in PVs of AIH (H) and HD (I). (J) Number of GDE^+^CD19^+^ B cells per PV. (K) Representative images showing free-floating (dotted arrow), cell-bound (solid arrow), endothelium-adherent (arrowhead), and transmigrating (solid arrow) GDE. Data are shown as mean ±SD. All P values as indicated.

Spatially, GDE were frequently detected in portal veins (PVs), periportal zones, sinusoids, and hepatocytes in AIH livers, whereas they were predominantly confined to PVs, periportal zones, and sinusoids in HD livers. GDE were detected in 94.15% ±12.67% of AIH PVs (102 PVs across 12 AIH cases), significantly more than in HD (71.67% ±28.33%; 53 PVs across 6 HD cases; *P* = 0.0029) (Fig. 3.F). In AIH, GDE were consistently detected in sinusoids and were more abundant in PVs and PV-connected sinusoids than in centrilobular regions (Fig. 3.G), aligning with the interface hepatitis pattern characteristic of AIH. Thus, GDE are present in both normal and AIH livers, with a higher burden and a predominant periportal distribution in AIH.

Within PVs, GDE were predominantly captured by B cells. Among GDE^+^ cells in AIH PVs, 90.85% ±18.86% were CD19^+^ B cells and 89.59% ±18.11% were CD19^+^CD68^+^ B cells, both far exceeding the proportion of GDE^+^CD19^⁻^CD68^+^ macrophages (4.99% ±14.35%; both *P* < 0.0001) (Fig. 3.H). In HD, 93.36% ±7.75% of GDE^+^ cells were CD19^+^ B cells, all of which co-expressed CD68 (Fig. 3.I). The number of GDE^+^CD19^+^ B cells per PV was higher in AIH than in HD (6.87 ±3.76 vs. 2.15 ±1.89, *P* = 0.0011) (Fig. 3.J). B cells are therefore the predominant cellular compartment for GDE capture within portal veins, with a marked increase in GDE-laden B cells in AIH livers.

GDE exhibited distinct distribution and trans-endothelial migration patterns. In AIH PVs, GDE were frequently observed free-floating (Fig. 3.K, row 1), cell-bound (Fig. 3.K, rows 2-5), or adherent to the endothelium (Fig. 3.K, row 1), whereas in HD they were predominantly cell-bound, with rare free bacteria in the circulation (Fig. 3.K, row 6). Similarly, GDE^+^ cells were detected floating freely and adhering to endothelial cells in both AIH and HD PVs. Critically, GDE^+^CD19^+^CD68^+^ B cells were observed transmigrating across the portal venous endothelium into the periportal space in AIH livers (Fig. 3.K, rows 3-5). Extravasation of GDE from PVs into the periportal space and hepatic parenchyma thus occurred via free leakage (Fig. 3.K, row 1) and intracellular transport, the latter mediated predominantly by B cells (Fig. 3.K, rows 1-6) and constituting the primary route in HD (Fig. 3.K, row 6). These observations demonstrate that GDE are mainly captured and transported by CD19^+^CD68^+^ B cells from PVs into the liver in both HD and AIH, whereas the high bacterial burden in AIH results in free intravascular GDE, in contrast to the exclusively cell-bound state in healthy livers.

Notably, GDE^+^CD68^+^CD19^+^ B cells were also detected in the central veins (CVs) of 25% (3/12) of AIH livers (Fig. 4.A), suggesting that B cells carrying GDE can reach the CVs in some AIH patients.

**Fig. 4.**
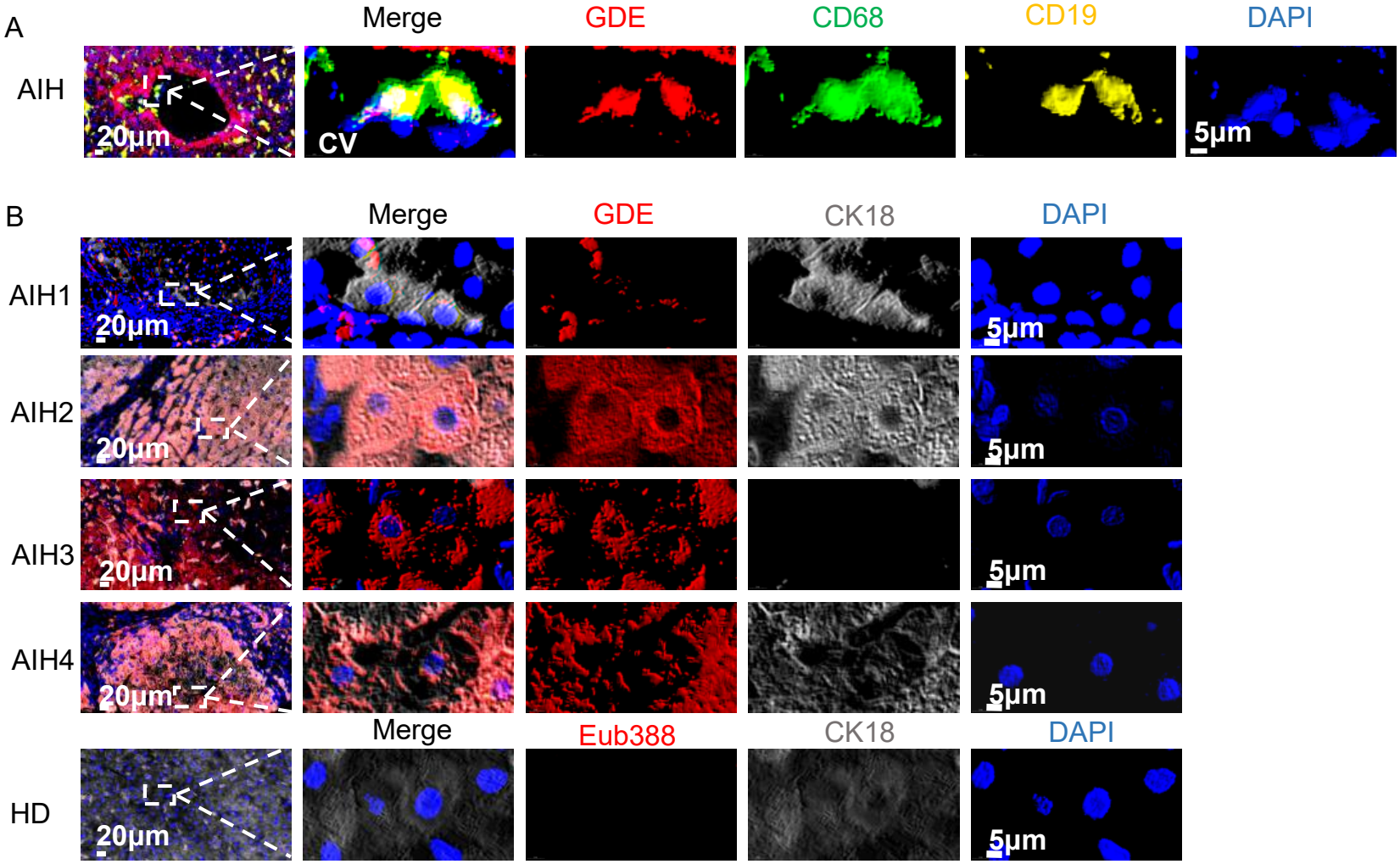
GDE are detected within central veins and hepatocytes in AIH livers. (A) B cells carrying GDE in the central veins of some AIH patients (3/12). (B) Co-staining with GDE-FISH and CK18 immunofluorescence showing the different morphological patterns of GDE within hepatocytes: scattered cytoplasmic spots (row 1), diffuse cytoplasmic filling (row 2), heavy infiltration with cellular damage and loss of CK18 (row 3), centrilobular region (row 4), and HD liver (row 5).

### 3.7 GDE Are Detected within Hepatocytes in AIH Livers

To examine whether enterobacteria enter hepatocytes, we co-stained liver sections by GDE-FISH with CK18, a cytoskeletal marker of hepatocytes. GDE were frequently observed within and between hepatocytes in the periportal zones and hepatic parenchyma of AIH livers, with more GDE^+^ hepatocytes at the interface than around the central veins (Fig. 3.G, 4.B). Morphologically, GDE exhibited heterogeneous patterns within hepatocytes, appearing as scattered cytoplasmic spots (Fig. 4.B, row 1) or diffusely filling the cytoplasm (Fig. 4.B, row 2). In areas of heavy bacterial infiltration, GDE^+^ hepatocytes were more numerous and displayed disrupted cellular morphology with reduced or undetectable CK18 expression, indicating cellular damage (Fig. 4.B, row 3). This severe cytopathic phenotype was more prevalent in interface hepatocytes (Fig. 4.B, rows 2-3) than in centrilobular regions (Fig. 4.B, row 4), whereas GDE^+^ hepatocytes were rare in HD (n = 6) (Fig. 4.B, row 5). These findings indicate that GDE exist within hepatocytes in AIH livers, particularly at the interface, consistent with the characteristic interface hepatitis of AIH.

Collectively, these spatial data visualize a “Trojan horse” mechanism in action: B cells capture GDE within the portal circulation, serve as primary vectors for trans-endothelial transport, and transmigrate into the parenchyma, shuttling gut-derived bacteria directly to the site of injury. The concurrent spillover of free bacteria from the portal venous system into the parenchyma further suggests that the B cell-mediated capture and transport system may be quantitatively overwhelmed under conditions of high bacterial burden in AIH livers.

### 3.8 CD19^+^CD68^+^ Phagocytic B Cells Dominate GDE Capture and Are Expanded in AIH Livers

We next quantified the hepatic B cell subsets involved in GDE capture. Quantitative immunofluorescence analysis of whole liver sections showed that, compared with HD, AIH livers harbored significantly higher percentages (among all nucleated cells) of CD19^+^ B cells (21.54% ±12.61% vs. 7.65% ±3.09%, *q* = 0.0002), CD68^+^ cells (13.10% ±7.29% vs. 6.29% ±2.50%, *q* = 0.0287), GDE^+^CD19^+^ B cells (14.83% ±10.41% vs. 2.49% ±1.23%, *q* = 0.0006), GDE^+^CD68^+^ cells (10.83% ±8.10% vs. 2.43% ±1.07%, *q* = 0.0149), and GDE^+^CD68^+^CD19^+^ B cells (10.39% ±7.42% vs. 2.43% ±1.07%, *q* = 0.0157) (Fig. 5.A); corresponding cell densities were similarly elevated (Fig. 5.B). Thus, both B cells and GDE-capturing B cells are expanded in AIH livers.

**Fig. 5.**
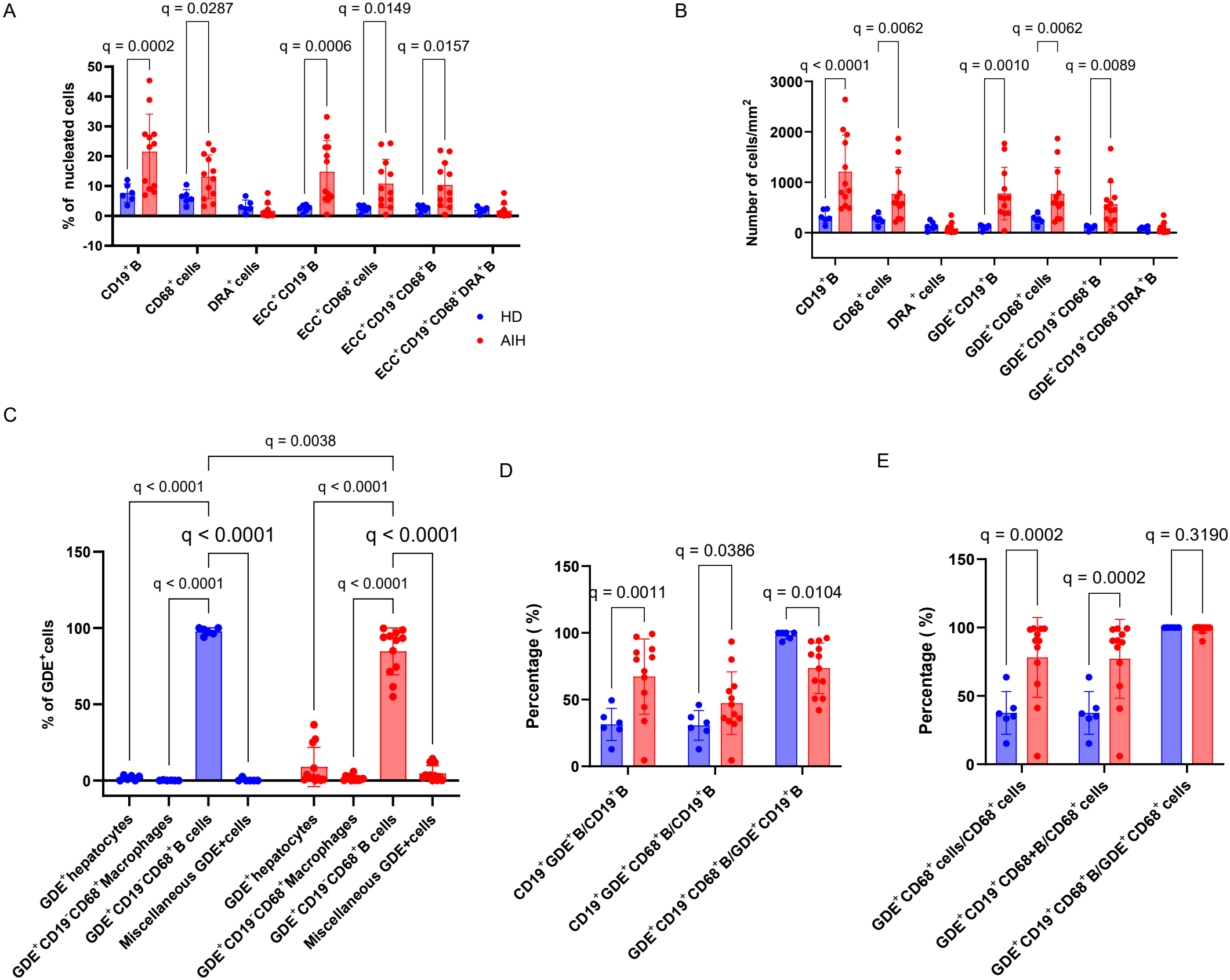
CD19+CD68+ phagocytic B cells dominate GDE capture in the liver. (A) Percentages of the indicated cell subsets among nucleated cells in AIH vs. HD. (B) Corresponding cell densities. (C) Composition of GDE^+^ cells: GDE^+^CD19^+^CD68^+^ cells, GDE^+^ hepatocytes, GDE^+^CD19^⁻^CD68^+^ macrophages, and miscellaneous GDE^+^ cells. (D) GDE^+^ and GDE^+^CD68^+^ fractions among CD19^+^ B cells. (E) Proportions of GDE^+^CD68^+^ and GDE^+^CD68^+^CD19^+^ cells among CD68^+^ cells, and CD19 co-expression among GDE^+^CD68^+^ cells. Data are shown as mean ±SD. All q values as indicated.

Among all GDE^+^ cells, GDE^+^CD19^+^CD68^+^ cells constituted the vast majority in both groups (97.73% ±2.28% in HD; 84.76% ±15.81% in AIH; Fig. 5.C), far exceeding GDE^+^ hepatocytes (1.73%±1.65% and 8.97% ±13.24%, respectively; *q* < 0.0001 for both groups), GDE^+^CD19^⁻^CD68^+^ macrophages (0.11% ±0.18% and 1.60%±1.73%; *q* < 0.0001 for both groups), and miscellaneous GDE^+^ cells (0.43% ±1.05% and 4.67% ±5.07%; *q* < 0.0001 for both groups) (Fig. 5.C). CD19^+^CD68^+^ cells therefore dominate GDE capture in both HD and AIH livers. Nevertheless, their share among GDE^+^ cells was significantly lower in AIH than in HD (84.76% ±15.81% vs. 97.73% ±2.28%, *q* = 0.0101), whereas the GDE^+^ hepatocyte fraction showed a reciprocal, albeit non-significant, increase (Fig. 5.C). This shift coincided with a marked increase in free-floating bacteria in the portal veins and sinusoids of AIH livers (Fig. 3.K, top row).

Consistent with this shift, the GDE^+^ fraction among CD19^+^ B cells were significantly higher in AIH than in HD (67.27% ±28.19% vs. 31.43% ±12.00%, *q* = 0.0011; Fig. 5.D), as were the GDE^+^CD68^+^ fraction among CD19^+^ B cells (47.33% ±23.42% vs. 30.68% ±11.10%, *q* = 0.0386; Fig. 5.D). Intrahepatic B cells in AIH are thus exposed to a higher bacterial burden, which may overwhelm their sequestration capacity and lead to a relative decline in B cell-mediated GDE clearance.

Notably, CD68 expression in GDE-capturing cells defines a B cell subset rather than macrophages. Among CD68^+^ cells, the proportions of GDE^+^CD68^+^ cells (78.13% ±29.15% vs. 37.59%±15.61%, *q* = 0.0002) and GDE^+^CD68^+^CD19^+^ cells (77.16% ±28.79% vs. 37.58% ± 15.61%, *q* = 0.0002) were both significantly higher in AIH than in HD (Fig. 5.E). Strikingly, CD19 co-expression among GDE+CD68+ cells was nearly absolute in both groups (99.99% ± 0.03% in AIH; 98.82% ±2.90% in HD; *q* = 0.3190; Fig. 5.E). This near-complete overlap explains why the proportions of GDE^+^CD68^+^ and GDE^+^CD68^+^CD19^+^ cells were virtually identical (10.83% ±8.10% vs. 10.39% ±7.42%; Fig. 5.A), confirming that, in the context of GDE capture, CD68 positivity specifically marks a phagocytic B cell subset rather than macrophages.

To determine the subcellular localization of GDE within B cells, we used structured illumination microscopy (SIM) to acquire three-dimensional (3D) images of individual B cells in AIH liver tissue (>10 fields of view with single B cells per specimen, n = 3). GDE, CD19, and CD68 signals were distributed throughout the entire volume of CD19^+^ B cells, detectable both at the cell surface and within the cytoplasm (Fig. 6.A; Video S1, S2). 3D colocalization analysis showed that GDE fluorescence peaks coincided with those of CD19 and CD68 across most cellular regions (Fig. 6.B; Video S1, S2), with Pearson correlation coefficients of 0.94 ±0.01 (CD19 ‒ GDE), 0.82 ±0.03 (CD19 ‒ CD68), and 0.84±0.03 (GDE ‒ CD68), indicating extensive three-way spatial overlap (Fig. 6.C, D). Consistently, Manders’ overlap analysis yielded M1 and M2 coefficients of 0.9987 ±0.0002 and 0.9667 ±0.0052 for CD19 versus GDE, 0.9839 ±0.0026 and 0.9881 ±0.0023 for CD19 versus CD68, and 0.9844 ±0.0022 and 0.9944 ± 0.0023 for GDE versus CD68, indicating that more than 96% of each signal colocalized with the other two throughout the entire B cell volume (Fig. 6.C, E).

**Fig. 6.**
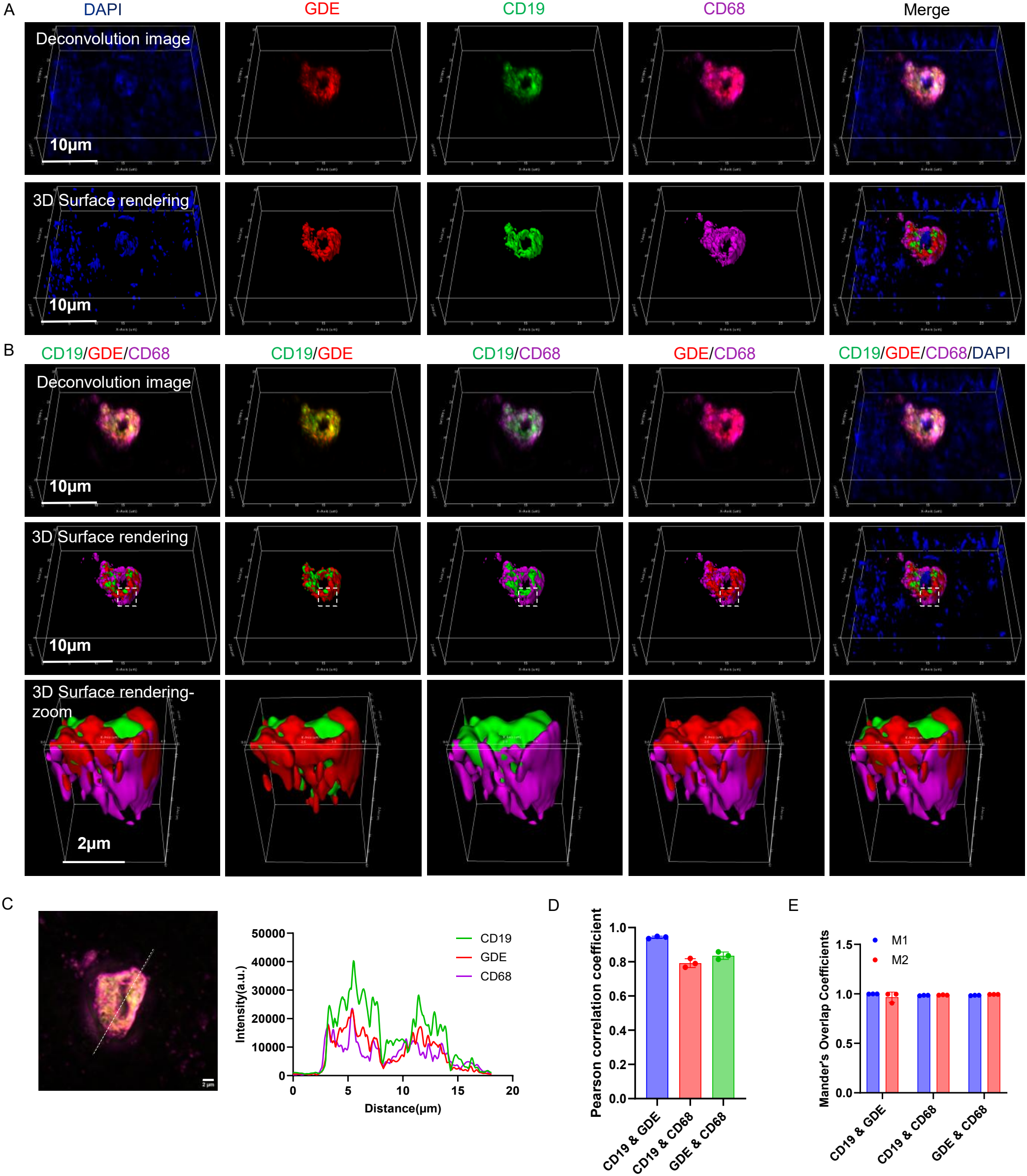
Three-dimensional colocalization of GDE, CD19, and CD68 in B cells. (A) Representative 3D SIM images showing the distribution of GDE, CD19, and CD68 throughout the entire volume of CD19^+^ B cells (n = 3; >10 fields of view with single CD19^+^ B cells per specimen). (B) Representative 3D colocalization analysis and surface rendering of GDE, CD19, and CD68 signals. (C) Representative colocalization analysis image for the three signal pairs. (D) Pearson correlation coefficients. (E) Manders’ M1 and M2 coefficients. Data are shown as mean ±SD.

Surface rendering further revealed close spatial associations among the three signals; notably, in most regions, GDE and CD19 signals appeared enclosed within CD68^+^ endolysosomal compartments (Fig. 6.B; Video S1, S2). These findings indicate that GDE, together with CD19, are internalized by B cells, and localize to CD68^+^ lysosomal compartments in AIH livers.

To test whether GDE-containing compartments acquire lysosomal characteristics consistent with phagolysosome formation, we combined GDE-FISH with mIF staining for CD19, CD68, and LAMP2 in AIH liver tissues (>10 fields of view with single B cells per specimen, n = 5). GDE^+^CD19^+^CD68^+^LAMP2^+^ B cells were detected in portal veins, periportal areas, and sinusoids (Fig. S2.A). The proportion of CD68^+^LAMP2^+^ cells among GDE^+^CD19^+^ B cells was significantly higher than that among GDE^⁻^CD19^+^ B cells (99.38% ±0.89% vs. 66.02% ±17.33%, *P* = 0.0308; Fig. S2.B), suggesting that GDE capture is associated with enhanced LAMP2 expression in CD19^+^ B cells. GDE fluorescence peaks coincided with LAMP2 and CD68 signals in discrete regions (Fig. S2.C), and CD68 peaks overlapped with LAMP2 in the corresponding areas (Fig. S2.C); quantitative analysis confirmed strong CD68-LAMP2 colocalization (Pearson’s r = 0.77 ±0.05; Manders’ M1 = 0.86 ±0.06; M2 = 0.94 ±0.03; Fig. S2.D). GDE-containing compartments in B cells thus acquire lysosomal characteristics, consistent with phagolysosome formation and subsequent GDE degradation. We therefore designate these CD19^+^CD68^+^ cells as phagocytic B (B_phag_) cells. Taken together, these data demonstrate that AIH livers are characterized by a marked expansion of the GDE^+^ B_phag_ subset.

### 3.9 Hepatic GDE Burden Is Quantitatively Linked to B Cell Activation and Antigen-Presenting Phenotype in AIH

To determine whether B cells, acting as APCs, become activated and upregulate HLA-DRA (a hallmark of APC activation) in AIH livers, we performed GDE-FISH/mIF co-staining. GDE^+^ B_phag_ cells co-expressed HLA-DRA, irrespective of their location, within portal veins, periportal zones, or sinusoids in both AIH and HD livers (Fig. 7.A). Although neither the proportion nor the density of HLA-DRA^+^ cells among nucleated cells differed between groups (Fig. 5.A, B), the proportion of GDE^+^ B_phag_ cells among HLA-DRA^+^ cells was significantly higher in AIH than in HD (96.74% ±5.95% vs. 69.68% ±15.10%, *P* = 0.0002) (Fig. 7.B). These findings indicate that GDE^+^HLA-DRA^+^ B_phag_ cells constitute the vast majority of activated HLA-DRA^+^ cells in AIH livers, corroborating the proteomic evidence that B cell-derived plasmablasts play a major role in MHC class II-mediated antigen presentation in AIH.

**Fig. 7.**
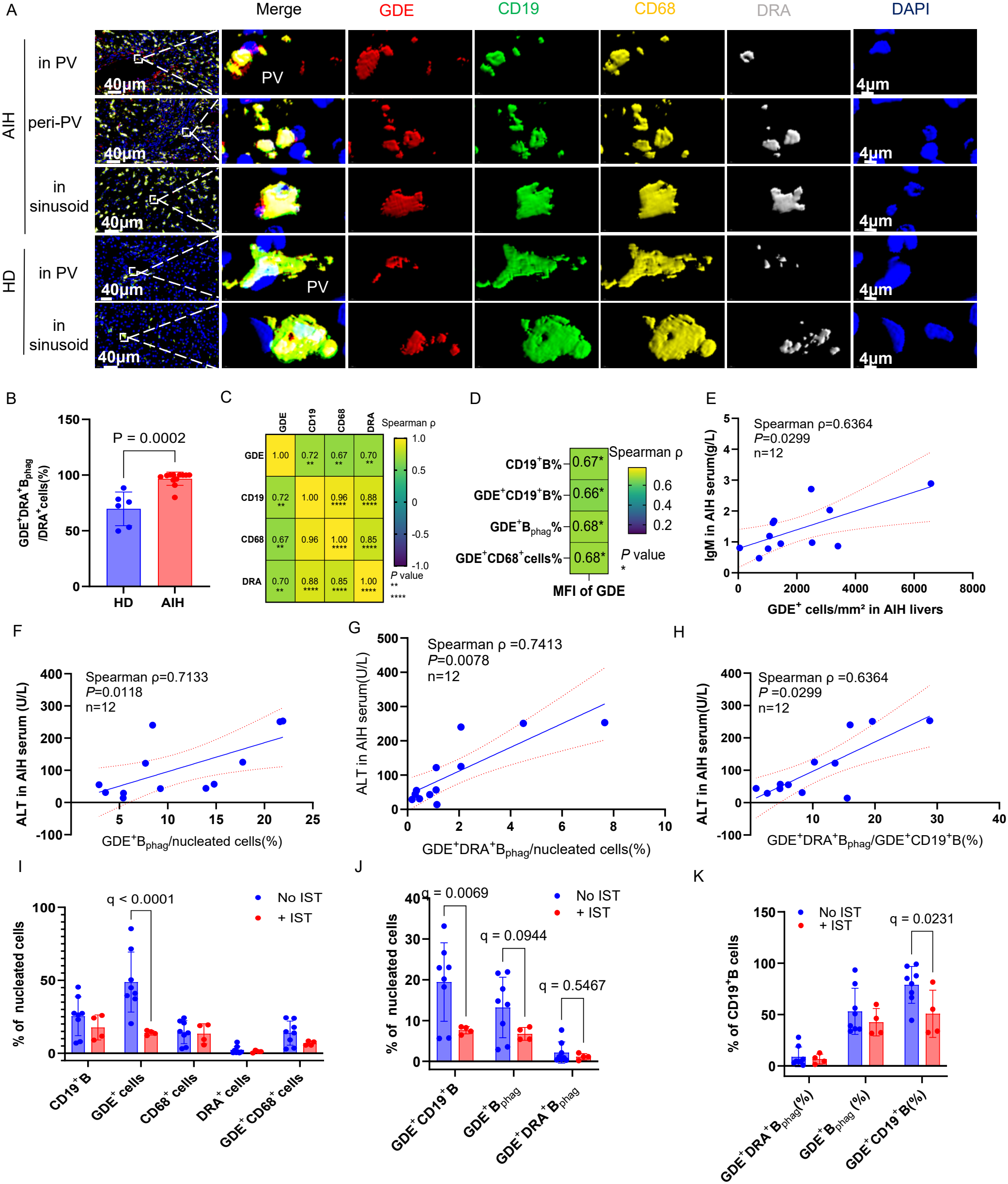
Hepatic GDE burden is quantitatively linked to B cell activation, liver injury, and immunosuppressive therapy. (A) Representative images of HLA-DRA expression in GDE^+^CD19^+^CD68^+^ B cells in portal veins, periportal zones, and sinusoids. (B) Percentage of GDE^+^ B_phag_ cells among HLA-DRA^+^ cells in AIH vs. HD. (C) Correlations of GDE MFI with the MFI of CD19, CD68, and HLA-DRA at the single-cell level, and intercorrelations among the three markers. (D) Correlations of GDE MFI with the percentages of CD19^+^ B, GDE^+^CD19^+^ B, GDE^+^ B_phag_, and GDE^+^CD68^+^ B cells among nucleated cells. (E) Correlation of hepatic GDE^+^ cell density with serum IgM. (F, G) Correlations of GDE^+^ B_phag_ (F) and GDE^+^DRA^+^ B_phag_ percentages among nucleated cells with serum ALT. (H) Correlations of GDE^+^DRA^+^ B_phag_ percentages among CD19^+^ B cells with serum ALT. (I, J) Percentages of GDE^+^ cells(I), GDE^+^CD19^+^ B cells(J), and total CD19^+^ cells(I) among nucleated cells in IST-naive vs. IST-treated AIH patients. (K) Proportion of GDE^+^CD19^+^ B cells among CD19^+^ B cells in IST-naive vs. IST-treated patients. Data are shown as mean±SD. All ρ, P, and q values as indicated.

At the single-cell level, the MFI of GDE correlated positively with that of CD19 (ρ = 0.72, *P* = 0.0008), CD68 (ρ = 0.67, *P* = 0.0022), and HLA-DRA (ρ = 0.70, *P* = 0.0013), and these markers were strongly intercorrelated (CD19 vs. CD68: ρ = 0.96, *P* < 0.0001; CD19 vs. HLA-DRA: ρ = 0.88, *P* < 0.0001; CD68 vs. HLA-DRA: ρ = 0.85, *P* < 0.0001) (Fig. 7.A, C). Among nucleated cells, the percentages of CD19^+^ B, GDE^+^CD19^+^ B, GDE^+^ B_phag,_ and GDE^+^CD68^+^ B cells each correlated significantly with GDE MFI (ρ = 0.67, *P* = 0.0202; ρ = 0.66, *P* = 0.0238; ρ = 0.68, *P* = 0.0185; and ρ = 0.68, *P* = 0.0185, respectively) (Fig. 7.D). Taken together, these data demonstrate that hepatic GDE burden is quantitatively associated with B cell abundance, phagocytic phenotype, and activation status.

We further examined whether B cells in AIH livers upregulate CD38, the hallmark of B cell activation and plasma cell differentiation (n = 12). Among CD19^+^ B cells, 99.88% ±0.27% co-expressed CD38, and 88.27% ±11.55% were GDE^+^CD19^+^CD38^+^ B cells (Fig. S3. A, B), indicating that virtually all hepatic B cells in AIH exhibit an activated phenotype. Collectively, these findings confirm that B cells in AIH livers are activated in both their antigen-presenting capacity and their humoral effector function, consistent with the proteomic data described above and with previous reports [31,32].

### 3.10 Hepatic GDE Burden Is Linked to Liver Injury via Phagocytic B Cells and Is Attenuated by Immunosuppressive Therapy in AIH

Next, we investigated the associations between hepatic GDE burden and matched serum immunoglobulin levels and liver function parameters in AIH patients (n = 12). The hepatic density of GDE^+^ cells correlated positively with serum IgM (ρ = 0.64, *P* = 0.0299) (Fig. 7.E). Moreover, among nucleated cells, the percentages of GDE^+^ B_phag_ cells and GDE^+^DRA^+^ B_phag_ cells both correlated with serum ALT (ρ = 0.71, *P* = 0.0118 and ρ = 0.74, *P* = 0.0078, respectively) (Fig. 7.F, G), and the proportion of GDE^+^DRA^+^ B_phag_ cells among GDE^+^ B cells likewise correlated with serum ALT (ρ = 0.64, *P* = 0.0299) (Fig. 7.H). Thus, both GDE^+^ B_phag_ cells and activated (HLA-DRA^+^) GDE^+^ B_phag_ cells are associated with hepatic injury in AIH, consistent with the proteomic analyses linking MHC class II upregulation, B cell differentiation, Ig production, and hepatic GDEP abundance to liver injury and serum IgG (Fig. 1.J, 2F).

We further investigated whether immunosuppressive therapy (IST) affects the hepatic GDE burden. Among nucleated cells, the percentages of GDE^+^ cells and GDE^+^CD19^+^ B cells were significantly higher in IST-naive AIH patients than in IST-treated patients (48.79% ±19.24% vs. 14.05% ±1.57%, *q* < 0.0001; and 19.44% ±9.61% vs. 7.63% ±0.91%, *q* = 0.0069, respectively) (Fig. 7.I, J). The proportions of GDE^+^ B_phag_ and GDE^+^DRA^+^ B_phag_ cells showed a similar decreasing trend in the IST group, although this did not reach statistical significance (Fig. 7.J), and no significant difference in total CD19^+^ cells was detected between groups (Fig. 7.I). Notably, among CD19^+^ B cells, the proportion of GDE^+^CD19^+^ B cells dropped from 78.98% ± 17.95 % in IST-naive patients to 50.86% ±23.00% in IST-treated patients (*q* = 0.0231) (Fig. 7.K). Collectively, these findings suggest that IST may reduce the hepatic bacterial burden in AIH, possibly in part by attenuating the capacity of B cells to capture bacteria, although a contribution from reduced intestinal permeability secondary to inflammation control cannot be excluded.

Between AIH patients without cirrhosis (7/12) and those with cirrhosis (5/12), no significant differences were observed in the percentage of GDE^+^ area, the proportion of GDE^+^ cells among nucleated cells, the density of GDE^+^ cells, or GDE MFI (all *P* > 0.05, data not shown), suggesting no apparent association between hepatic bacterial burden and cirrhosis in the AIH patients examined.

In summary, these quantitative spatial analyses reveal tight, multilevel correlations among hepatic GDE burden, the abundance of activated phagocytic B cells, and liver injury in AIH, further supporting the hypothesis that GDE translocation may drive the local hepatic B cell response.

## 4. Discussion

This study delineates a potential novel mechanism in AIH in which B lymphocytes function as critical cellular vectors in a gut-liver axis circuit. Through multimodal analyses integrating proteomics, spatial imaging, and clinical correlations, we provide evidence that B cells may act as “Trojan horses”-capturing GDE from the portal circulation, differentiating into plasmablasts within the liver, and driving local immunoglobulin (Ig) production and MHC class II upregulation while shuttling bacteria into the hepatic parenchyma. Although causality remains to be experimentally tested, this pathway offers a potential mechanistic framework for B-cell hyperactivity in AIH [10,14], extending beyond autoantibody secretion to encompass direct pathogen handling [18,19].

Our findings extend the understanding of B-cell functions in autoimmune liver disease. Although previous studies have highlighted plasma cells, ectopic germinal centers, and the efficacy of B-cell depletion [13,16,17], the triggers and spatial dynamics of intrahepatic B-cell activation have remained unclear. Here, we identify gut-derived enterobacterial proteins as key correlates of B-cell-centric pathology: 20 GDEPs were elevated in AIH livers and broadly correlated with hepatic MHC class II molecules, immunoglobulins, and plasmablast markers, suggesting that translocated microbial products are intimately linked to B-cell engagement. This notion is consistent with evidence that translocating gut pathobionts and their antigens can shape autoreactive B– and T-cell responses [26,27,33], and aligns with recent studies and reviews implicating gut barrier dysfunction, dysbiosis, and bacterial translocation in AIH and other autoimmune liver diseases [34,35]. *Enterobacteriaceae* are expanded in the gut microbiota of AIH patients [27‒29]; whether specific GDEPs act as direct B-cell immunogens, molecular mimics, or adjuvant-like signals remains to be determined.

The spatial data provide direct visualization supporting the “Trojan horse”model. GDE were preferentially localized to portal veins, with a higher burden in AIH, and within portal veins they were captured predominantly by CD19^+^CD68^+^ B cells, which exhibited HLA-DRA upregulation, co-expressed CD38 and transmigrated into the periportal space. The near-exclusive capture of GDE by B cells, as opposed to classical macrophages, highlights a prominent role for this subset, particularly under low-burden conditions [21,36]; we therefore operationally define CD19^+^CD68^+^ cells as phagocytic B cells (B_phag_), pending functional validation. Phagocytic and microbicidal capacities coupled with antigen presentation to CD4^+^ T cells have been documented in B-1like B cells [36], and our data extend this concept to the human liver. A parallel for *Enterobacteriaceae* exploiting host transport along the gut-liver axis was recently provided by Klebsiella pneumoniae, whose gut-liver translocation promotes hepatocarcinogenesis in mice [37,38], underscoring that enterobacterial translocation can be a driver, rather than merely a bystander, of liver pathology.

A key observation is that a substantial fraction of detectable GDE in AIH resides outside B cells despite increased absolute B cell numbers, with abundant free bacteria spilling from portal veins into the parenchyma, whereas in healthy livers nearly all GDE remain B cell-associated. This suggests that B cell capture capacity may be quantitatively overwhelmed in AIH, a possible “capture saturation” threshold at which physiological containment fails, leading to parenchymal bacterial dissemination. The presence of GDE within hepatocytes, particularly at interface zones, further supports this pathological consequence and provides a plausible microbial contribution to the interface hepatitis that defines AIH histology. However, formal demonstration of this dynamic process will require longitudinal or functional studies to distinguish saturation from alternative mechanisms, such as B cell dysfunction or phenotypic alteration.

Clinical correlations linked hepatic GDE burden, GDE^+^ B_phag_ cells, and GDEP abundance to serum ALT, AST, IgM, and IgG levels. The association of GDEPs with female sex parallels the known epidemiology of AIH [39], and the attenuation of hepatic bacterial burden under immunosuppressive therapy further ties this pathway to treatment response. Potential therapeutic targets emerging from this model include the gut microbiome (GDE), phagocytic B cells, and the plasmablast differentiation pathway, although their therapeutic exploitation requires further preclinical validation [40,41].

## 5. Limitations and Future Directions

This study has several limitations. First, the correlative nature of the data does not establish causality; gnotobiotic animal models with defined GDE colonization, or B cell-specific genetic manipulations, are needed to confirm a direct pathogenic role. Second, the moderate cohort size warrants validation in multi-center studies. Third, the molecular mechanisms by which GDE and their proteins engage B cells, including the receptor(s) and signaling pathways involved, remain unknown [20]. Fourth, GDE-FISH detects bacterial 16S rRNA and therefore does not distinguish live from dead bacteria; future studies should assess bacterial viability and attempt cultivation. Finally, the cross-sectional design cannot determine whether GDE translocation is a primary driver or a secondary consequence of inflammation-induced gut barrier disruption [25]; prospective longitudinal sampling and interventional studies will be required to resolve this question.7

## 6. Conclusion

In conclusion, we identify a potential gut-liver axis mechanism in AIH in which B cells may serve as “Trojan horses”, shuttling gut-derived *Enterobacteriaceae* into the liver and promoting B cell activation and local immunoglobulin production. Gut-derived *Enterobacteriaceae* and CD19^+^CD68^+^ phagocytic B cells represent potential diagnostic and therapeutic targets, deepening our understanding of AIH immunobiology.

## Data availability statement

Raw and processed data from the proteomic analyses have been deposited in the iProX integrated proteome resources (https://www.iprox.cn) under the dataset identifier PXD078088 and will be publicly available as of the date of publication. All other data are available from the corresponding author upon reasonable request.

## CRediT authorship contribution statement

**Y. W.**: Conceptualization, Formal analysis, Funding acquisition, Data curation, Project administration and Writing-original draft. **C. H., Y. L., S. Z., H. Z., and Y. L.**: Resources. **C. H., Y. L. and X. W.**: Visualization, Data Curation and Formal analysis. **Y. Q.**: Software and Methodology. **W. G., Z. L., B. S., Y. G., Y. G., L. K., F. X., S. G., S. L. and Q. C.:** Visualizaiton, Formal analysis and Methodology. **Y. Z. and Y. G.:** Funding acquisition. **Y. Z., B. L. and Y. F.:** Writing-review and Supervision.

## Abbreviations

AIH: autoimmune hepatitis
HD: healthy donor
FC: fold change
SD: standard deviation
ρ: Spearman correlation coefficient
r: Pearson correlation coefficient
P: P value
q: adjusted P value
MHC: major histocompatibility complex
HLA: human leukocyte antigen
Ig: immunoglobulin
IGHG1-4: immunoglobulin heavy constant gamma 1-4
IGHM: immunoglobulin heavy constant mu
IGHA1/2: immunoglobulin heavy constant alpha 1/2
MZB1: marginal zone B and B1 cell-specific protein
SDC1 (CD138): syndecan-1
BLNK: B cell linker protein
PV: portal vein
CV: central vein
GDE: gut-derived *Enterobacteriaceae*
GDEP: GDE protein
B_phag_ cell: CD19^+^CD68^+^ phagocytic B cell
FISH: fluorescence in situ hybridization
mIF: multiplex immunofluorescence
SIM: structured illumination microscopy
LAMP2: lysosomal-associated membrane protein 2
CK18: cytokeratin 18
IST: immunosuppressive therapy
KEGG: Kyoto Encyclopedia of Genes and Genomes
MFI: mean fluorescence intensity
WBC: white blood cell
ALB: albumin

## Acknowledgments

We sincerely thank Professor Chunhong Ma from Shandong University for beneficial discussions. We appreciate Liping Wang and Zhe Xi from Servicebio (Wuhan, China) for skilled technical support in FISH, IF staining and analysis. We also acknowledge Engineer Qing Wang and Xiaoyun Shang from Beijing QLbio (Qinglian Biotech Co., Ltd., Beijing, China) for valuable suggestions regarding bioinformatics analysis. We are grateful to Dr. Kaikun Xu from the State Key Laboratory of Proteomics, Beijing Proteome Research Center, for assistance with data deposition. The graphical abstract was created in BioRender.

