## supplementary table S1 and figure S1-3 for "Gut-derived *Enterobacteriaceae* within hepatic B cells associate with B cell activation and immunoglobulin production in autoimmune hepatitis: evidence for a putative Trojan horse mechanism"


#### Table of Supplementary Contents


1. Table S1. Clinical characteristics of AIH Cohort 1 and Cohort 2
2. Supplementary Patients and Methods
3. Supplementary Figure captions


#### 1. Table S1. Clinical characteristics of AIH Cohort 1 and Cohort 2

| Clinical parameters | Cohort 1 (n = 17) | Cohort 2 (n = 12) | *P* value |
| --- | --- | --- | --- |
| Female, n (%) | 15 (88.2%) | 8 (66.7%) | 0.1726 |
| Age (years) | 54 (42, 68) | 48 (40, 64) | 0.3758 |
| ALT (U/L) | 57 (40, 152) | 55 (37, 181) | 0.8692 |
| AST (U/L) | 90 (73, 225) | 70 (34, 215) | 0.2899 |
| Tbil (μmol/L) | 31.00 (18.90, 48.40) | 60.10 (22.10, 76.03) | 0.2899 |
| ALB (g/L) | 33.80 (31.00, 37.50) | 34.50 (27.85, 41.65) | 0.8141 |
| IgG (g/L) | 26.00 (21.00, 27.00) | 23.15 (19.70, 27.10) | 0.642 |
| GGT (U/L) | 181 (50, 200) | 83 (74, 172) | 0.8324 |
| ALP (U/L) | 121 (99, 162) | 111 (86, 128) | 0.3714 |
| WBC ($×10^9$/L) | 5.44 (4.43, 6.43) | 4.92 (4.50, 6.12) | 0.8943 |

Notes: Between-group differences in sex were assessed using Fisher’s exact test, and continuous variables were compared using the Mann-Whitney U test. All statistical analyses were two-sided, and $P < 0.05$ was considered statistically significant.

#### 2. Supplementary Patients and Methods

##### 2.1 Ethics statement and patient samples

Formalin-fixed, paraffin-embedded (FFPE) liver biopsy specimens and matched serum samples were obtained from 29 patients with a probable or definitive diagnosis of autoimmune hepatitis (AIH)–Cohort 1 (n = 17) for proteomic analysis and Cohort 2 (n = 12) for fluorescence in situ hybridization/immunofluorescence (FISH/IF), and from 6 healthy donors for liver transplantation (HD). The diagnosis of AIH was established according to the 2008 simplified diagnostic criteria of the International Autoimmune Hepatitis Group (IAIHG), with a total score $\geq 6$ indicating “probable AIH” or “definite AIH” [1], and eligible patients were 18–80 years of age. All AIH patients had received conventional liver protecting treatment, but none of them had used proton pump inhibitors, probiotic and CAR-T therapy before liver biopsy. The study was conducted in accordance with the ethical guidelines of the 1975 Declaration of Helsinki and was approved by the Ethics Committee of Beijing You An Hospital, Capital Medical University (Approval No. LL-2024-122-K). Written informed consent was obtained from all participants. The six HD liver samples were obtained from deceased organ donors whose livers were evaluated for transplantation; small liver tissue samples were collected for pathological test during organ procurement under ethical approval (Beijing You An Hospital Ethics Committee, Approval No. LL-2024-122-K). All donors passed standard donor evaluation (no chronic liver disease, no active infection, normal liver function), consistent with their normal serum alanine aminotransferase (ALT) / aspartate aminotransferase (AST) (Table 1). Serum levels of ALT, AST, immunoglobulin G (IgG), and albumin (ALB) were measured using standard clinical laboratory assays. Histological sections were scanned with a panoramic slide imaging system (Pannoramic MIDI, 3DHISTECH Ltd., Hungary), and images were acquired using an upright optical microscope (Nikon Eclipse E100, Nikon, Japan) and visualized with CaseViewer software (3DHISTECH Ltd., Hungary).

#### 2.2 Proteomic analysis

Proteomic profiling was performed using isobaric tags for relative and absolute quantification (iTRAQ) following established protocols [2]. Briefly, proteins were extracted from liver tissue samples, followed by reduction, alkylation, and tryptic digestion. The resulting peptides from each sample were labeled with distinct iTRAQ reagents and pooled in equal amounts. Mass spectrometry (MS/MS) analysis was conducted by QLbio (Beijing, China). Raw MS/MS data were searched against the UniProt human proteome database (https://www.uniprot.org) supplemented with a bacterial protein database. Differentially expressed proteins (DEPs) were defined as those with a fold change（FC） $> 1.5$ and $q < 0.05$ for host proteomic data, and FC $> 2.0$ and $q < 0.05$ for gut-derived *Enterobacteriaceae* proteins. Kyoto Encyclopedia of Genes and Genomes (KEGG) pathway enrichment, Gene Ontology (GO) enrichment, Venn diagram, volcano plot, and heatmap analyses were performed using the BioLadder online platform (bioladder.cn) as previously described [3].

#### 2.3 Fluorescence in situ hybridization (FISH)

##### 2.3.1 Tissue processing and sectioning

Serial 7-μm sections from FFPE human liver biopsies were mounted on charged slides, deparaffinized in xylene, and rehydrated through a graded ethanol series.

##### 2.3.2 Bacterial detection by FISH

Hybridization was performed using a Cy3-labeled Enterobacteriaceae-specific probe (Enter1432: 5′-Cy3-CTTTTGCAACCCACT-3′) [4]; a universal bacterial 16S rRNA probe (Eub388: 5′-Cy3-GCTGCCTCCCGTAGGAGT-3′) served as a positive control [5]. Following rehydration, heat-induced epitope retrieval was performed in EDTA buffer (pH 8.0) at 95°C for 20 min, and sections were permeabilized with lysozyme (10 mg/mL; Sigma-Aldrich, St. Louis, MO, USA) at 37°C for 25 min. Hybridization was carried out at 50°C for 2 h in a humidified chamber using PNA hybridization buffer, followed by two stringency washes in pre-warmed wash buffer (50 mM Tris/HCl, 0.9% NaCl, pH 10) at 55°C for 25 min each.

#### 2.4 Multiplex immunofluorescence (mIF)

Following FISH, antigen retrieval was performed in citrate buffer (pH 6.0) at 95°C for 15 min, and sections were blocked with 3% bovine serum albumin (BSA) for 30 min. A three-plex tyramide signal amplification (TSA) panel was applied sequentially with the following conjugated primary antibodies: anti-CD19-iF488-Tyramide (#90176, Cell Signaling Technology [CST], Danvers, MA, USA; 1:10000), anti-CD68-iF647-Tyramide (#GB115723, Servicebio, Wuhan, China; 1:5000), anti-HLA-DRA-iF700-Tyramide (#97971, CST; 1:5000), anti-CD38-iF647-Tyramide (#GB114831, Servicebio; 1:1000), and anti-LAMP2-iF488-Tyramide (#GB11848, Servicebio; 1:1000)，as well as anti-Cytokeratin 18 (#MA1-19039, Thermo Fisher Scientific, USA, 10μg/ml). All antibodies were validated for specificity and compatibility in FFPE liver tissue. Microwave-assisted stripping (citrate buffer, pH 6.0) was performed between TSA cycles to prevent cross-reactivity.

#### 2.5 Imaging and computational analysis

Slides were mounted with ProLong Diamond Antifade Mountant (Thermo Fisher Scientific, Waltham, MA, USA). Whole-slide imaging was performed at 20× magnification using a multispectral imaging system (LG-FS80, Servicebio, China). Cell segmentation, phenotyping, and bacterial colocalization were quantified using a customized pipeline in HALO AI (Indica Labs, Albuquerque, NM, USA). A minimum of five portal tracts per case were analyzed in a blinded manner by two independent investigators.

#### 2.6 Multimodality structured illumination microscopy (SIM) imaging

SIM images were acquired on a Multi-SIM imaging system (NanoInsights-Tech Co., Ltd., Beijing, China) equipped with a 100×/1.49 NA oil-immersion objective (Nikon CFI SR HP Apo) and a Photometrics Kinetix camera. Images were acquired in 3D-SIM mode with laser powers of 300 mW (405 nm), 77 mW (488 nm), 127.5 mW (561 nm), and 4.5 mW (640 nm) and an exposure time of 50 ms. Serial Z-stack sectioning was performed at 405-nm intervals, with at least 18 slices per field of view. Images were reconstructed using SIM Imaging Analyser software (NanoInsights-Tech). Colocalization analysis based on Pearson’s correlation coefficient was performed using DeepInsight software (NanoInsights-Tech). For 3D visualization, reconstructed volume stacks were oriented to predefined viewing angles in DeepInsight to obtain volume-rendered snapshots, and maximum-intensity projection (MIP) images were generated from the reconstructed 3D stacks. Line-scan fluorescence intensity profiles were acquired from the MIP images using ImageJ 1.54p.

#### 2.7 Colocalization of fluorescence signals in B cells

The subcellular localization of proteins in B cells was analyzed by SIM imaging. Liver tissues were co-stained by GDE-FISH with CD68/CD19 mIF or with CD68/LAMP2 mIF. SIM imaging was performed on fields containing single B cells (at least 10 fields of view per specimen). To enable colocalization analysis under the three-color (red/green/blue) limitation, pseudo-coloring was used. Fluorescence intensity per pixel was measured along a line trajectory drawn in ImageJ to generate plot profiles. Colocalization was further analyzed with ImageJ’s Coloc 2 to assess pixel-by-pixel overlap of GDE, CD68, and CD19, or of GDE, CD68, and LAMP2. Pearson’s correlation coefficient and Manders’ colocalization coefficients (M1 and M2) were calculated with ImageJ and GraphPad Prism 11. Pearson’s coefficient ranges from −1 to 1, with 1 indicating complete positive correlation, 0 no correlation, and −1 complete negative correlation; M1 represents the proportion of the channel-1 signal overlapping the channel-2 signal, and M2 the converse (both range from 0 to 1). Colocalization is generally considered good when M > 0.6–0.7 [6].

#### 2.8 Subcellular localization of GDE within B cells

Following FISH and mIF staining, SIM images were acquired on the Multi-SIM system. Fields containing single B cells were imaged (>10 fields of view per specimen), and 3D deconvolution images and surface renderings were constructed and analyzed for colocalization. Regions containing GDE signals were further magnified to examine the subcellular localization of GDE within individual B cells.

#### 2.9 Statistical analysis

Statistical analyses were performed using GraphPad Prism version 11 (GraphPad Software Inc., San Diego, CA, USA). Normality of the datasets was assessed using the Shapiro–Wilk test. For host proteomic data, multiple comparisons were performed by two-way ANOVA with false discovery rate (FDR) control using the two-stage linear step-up procedure of Benjamini, Krieger, and Yekutieli, with a significance threshold of $q < 0.05$. The focused analysis of gut-derived Enterobacteriaceae proteins (GDEPs) applied the more stringent threshold FC > 2.0 and $q < 0.05$ to the 184 quantifiable GDEPs. Non-parametric Spearman correlations were calculated between paired datasets (e.g., Ig light chains vs. other proteins, and clinical parameters vs. protein abundance or cell subsets), with visualization by correlation matrices and grouped analyses. For clinical variables, continuous variables (e.g., age, ALT, AST, immunoglobulins) were compared using the Mann–Whitney U test (non-normally distributed data) or Student’s t test (normally distributed data), and categorical variables (e.g., sex) were analyzed using Fisher’s exact test given the small sample sizes. For imaging quantification, between-group differences were assessed using the Mann–Whitney U test or unpaired t test as appropriate, with Benjamini–Hochberg adjustment (q) where indicated. Comparisons of cell subsets between AIH patients with and without immunosuppressive therapy were performed by two-way ANOVA with FDR control (two-stage linear step-up procedure of Benjamini, Krieger, and Yekutieli), with a significance threshold of $q < 0.05$. Data are expressed as mean ± standard deviation. All tests were two-sided, and $P$ (or $q$) < 0.05 was considered statistically significant (*$P < 0.05$, **$P < 0.01$, ***$P < 0.001$, ****$P < 0.0001$), unless otherwise specified.

### 3. Supplementary Figure Captions

**Fig. S1. Ig light chains and their correlations in AIH livers.** (A) Hepatic levels of IGLC2, IGKC, and KV315 in AIH vs. HD. (B,C) Correlation matrix of light chains with MHC-II molecules, Ig heavy chains, and B cell markers (B) as well as with clinical parameters (C).

**Fig. S2. Colocalization of GDE, CD68, and LAMP2 in B cells in AIH livers.** (A) Representative images of $GDE^+CD19^+CD68^+LAMP2^+$ B cells in portal veins (row 1), periportal areas (row 2), and sinusoids (rows 3–4). (B) Comparison of the percentage of $CD68^+LAMP2^+$ cells between $GDE^+$ and $GDE^-$ $CD19^+$ B cells. (C) Representative pixel-by-pixel fluorescence profiles for GDE, LAMP2, and CD68. (D) Pearson’s correlation coefficient and Manders’ M1/M2 coefficients for CD68–LAMP2 colocalization (>10 fields of view with single B cells per specimen, n = 5). Error bars represent SD. P values are shown on the graph.

**Fig. S3. CD38 expression in hepatic B cells in AIH.** (A) Representative images of CD38 co-expression in $CD19^+$ B cells in portal veins (top row), periportal areas (middle row), and sinusoids (bottom row). (B) Proportion of $GDE^+CD19^+CD38^+$ B cells among $CD19^+$ B cells.

**Video S1, S2. Representative rotating three-dimensional deconvolution(S1) and surface rendering (S2) videos of GDE (red), CD19 (green), and CD68 (magenta) as well as cell nucleus(blue) in B cells in the AIH liver**.

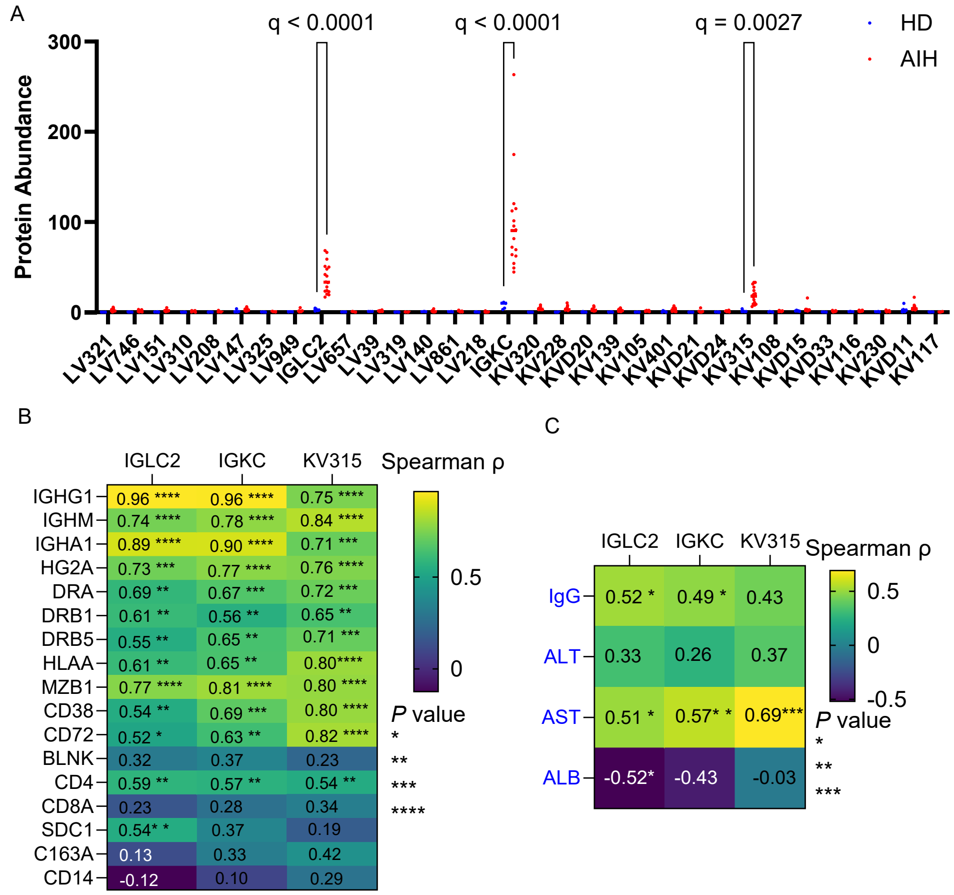

A
Protein Abundance
300
200
100
0
q < 0.0001
q < 0.0001
q = 0.0027
HD
AIH
LV321
LV746
LV151
LV310
LV208
LV147
LV325
LV949
IGLC2
LV657
LV39
LV319
LV140
LV861
LV218
IGKC
KV320
KV228
KVD20
KV139
KV105
KV401
KVD21
KVD24
KV315
KV108
KVD15
KVD33
KV116
KV230
KVD11
KV117
B
IGLC2 IGKC KV315
IGHG1 0.96 **** 0.96 **** 0.75 ****
IGHM 0.74 **** 0.78 **** 0.84 ****
IGHA1 0.89 **** 0.90 **** 0.71 ***
HG2A 0.73 *** 0.77 **** 0.76 ****
DRA 0.69 ** 0.67 *** 0.72 ***
DRB1 0.61 ** 0.56 ** 0.65 **
DRB5 0.55 ** 0.65 ** 0.71 ***
HLAA 0.61 ** 0.65 ** 0.80****
MZB1 0.77 **** 0.81 **** 0.80 ****
CD38 0.54 ** 0.69 *** 0.80 ****
CD72 0.52 * 0.63 ** 0.82 ****
BLNK 0.32 0.37 0.23
CD4 0.59 ** 0.57 ** 0.54 **
CD8A 0.23 0.28 0.34
SDC1 0.54* * 0.37 0.19
C163A 0.13 0.33 0.42
CD14 -0.12 0.10 0.29
Spearman ρ
0.5
0
P value
*
**
***
****
C
IGLC2 IGKC KV315
IgG 0.52 * 0.49 * 0.43
ALT 0.33 0.26 0.37
AST 0.51 * 0.57* * 0.69***
ALB -0.52* -0.43 -0.03
Spearman ρ
0.5
0
-0.5
P value
*
**
***


Fig.S1

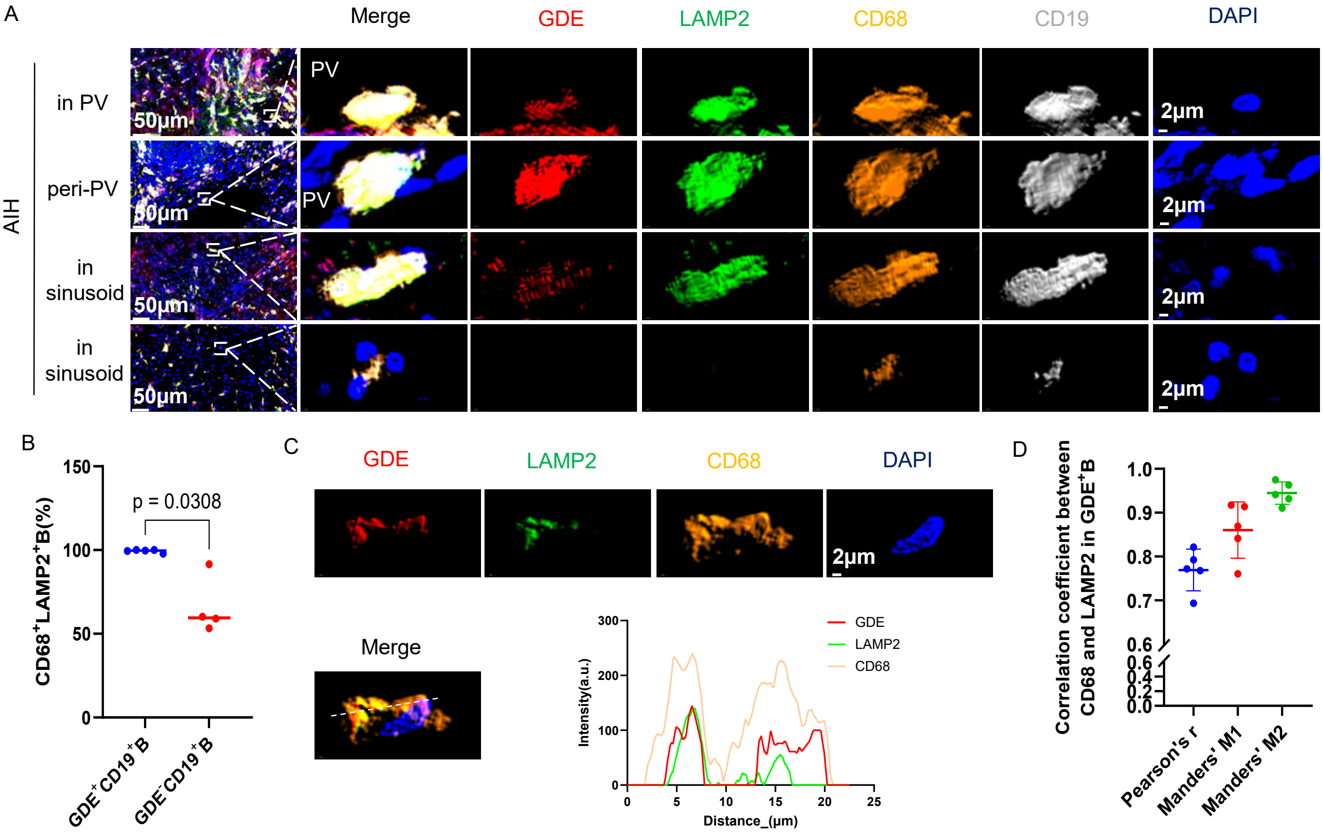


A
Merge
GDE
LAMP2
CD68
CD19
DAPI
AIH
in PV
50μm
PV
2μm
peri-PV
50μm
PV
2μm
in sinusoid
50μm
2μm
in sinusoid
50μm
2μm
B
$CD68^+LAMP2^+B(\%)$
150
100
50
0
p = 0.0308
$GDE^+CD19^+B$
$GDE^-CD19^+B$
C
GDE
LAMP2
CD68
DAPI
2μm
Merge
Intensity(a.u.)
300
200
100
0
0 5 10 15 20 25
Distance_(μm)
GDE
LAMP2
CD68
D
Correlation coefficient between CD68 and LAMP2 in $GDE^+B$
1.0
0.9
0.8
0.7
0.6
0.6
0.4
0.2
0.0
Pearson's r
Manders' M1
Manders' M2


Fig.S2

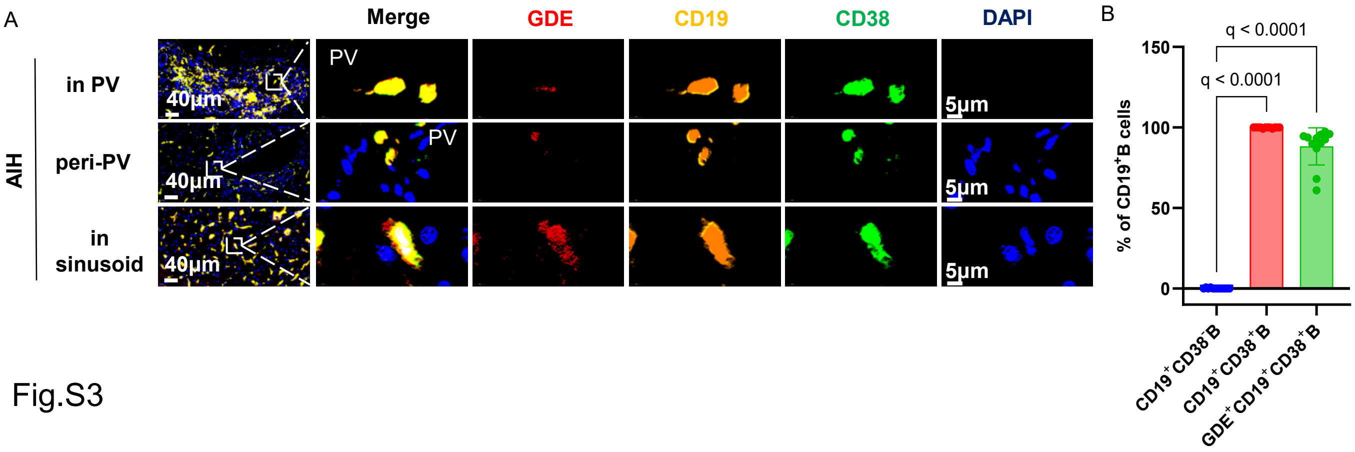

A
Merge
GDE
CD19
CD38
DAPI
AIH
in PV
40μm
PV
5μm
peri-PV
40μm
PV
5μm
in sinusoid
40μm
5μm
B
% of $CD19^+$B cells
150
100
50
0
q < 0.0001
q < 0.0001
$CD19^+CD38^-$B
$CD19^+CD38^+$B
$GDE^+CD19^+CD38^+$B


Fig.S3
